# Multi-Ancestry Drug-Target Mendelian Randomisation and 83-Subpopulation GenomeIndia Translational Audit of LPA and PCSK9 Inhibition

**DOI:** 10.64898/2026.12.13.26370344

**Authors:** Soumyajit Mondal, Atanu Kumar Dutta

## Abstract

**Background:** Elevated lipoprotein(a) [Lp(a)] accounts for an estimated 9.5% population-attributable risk of myocardial infarction in South Asians, yet RNA-targeted *LPA*-lowering therapies are advancing through late-stage trials anchored predominantly in European cohorts. Whether genetically proxied *LPA* inhibition provides concordant cardiometabolic protection in South Asians—and how European genetic instruments, colocalised causal leads, and natural loss-of-function alleles distribute across India’s 83 subpopulations—remains undefined.

**Methods:** We conducted a two-arm, multi-ancestry drug-target Mendelian randomisation (MR) and translational genomic audit benchmarking *LPA* inhibition against *PCSK9* inhibition. In Arm 1A (European discovery), independent cis-acting instruments (±100 kb, p < 5 × 10^−8^, r^2^ < 0.001) for plasma Lp(a) and PCSK9 were tested against coronary artery disease (CAD), ischaemic stroke, type 2 diabetes (T2D; zero-overlap FinnGen R10 safety endpoint), and low-density lipoprotein cholesterol (LDL-C; positive control), complemented by Bayesian colocalisation. In Arm 1B, causal concordance was evaluated in Pan-UK Biobank South Asians (SAS) using Cochran’s Q heterogeneity testing. In Arm 2, all Arm 1 cis-instruments, colocalisation leads, and high-confidence predicted loss-of-function (pLoF) variants were audited across 9,768 whole genomes and all 83 constituent subpopulations of GenomeIndia, quantifying Wahlund-corrected homozygosity (∑w_i_q_i_^2^) and intra-India linguistic-group transferability.

**Results:** Genetically proxied *LPA* lowering reduced CAD risk in Europeans with high colocalisation support and virtually identical effect direction in South Asians (p_het_ = 0.98), mirroring *PCSK9* (Table 1, Figure 2). Neither target increased T2D risk. In GenomeIndia, European colocalisation leads attenuated severely across all 83 subpopulations: *LPA* rs118039278 reached MAF ≥ 5% in 0% of Indian groups (10-fold rarer overall; Indo-European mean 1.02% vs. Austroasiatic 0.04%), and *PCSK9* rs11591147 (p.Arg46Leu) failed to reach even 1% MAF in any subpopulation (43-fold rarer; 97.6% R^2^ loss). Conversely, *PCSK9* rs7525503 was polymorphic in 100% of subpopulations and common (MAF ≥ 5%) in 78.3% (3.41-fold higher projected R^2^; Tables 2 & 4, Figures 4A & 5A). Subpopulation deconvolution revealed a 1.69-fold Wahlund inflation in natural *LPA* homozygotes (205.2 vs. 124.6 per 100,000 under pan-Indian HWE), peaking at 17.05% cumulative pLoF allele frequency (∼1 in 3.2 carriers) in Western Ghats Dravidian tribal populations (Table 3, Figure 5B).

Figure 2.
Multi-ancestry drug-target Mendelian randomisation forest plot comparing European discovery (Arm 1A) and South Asian replication (Arm 1B) odds ratios per 1-SD genetically proxied LPA and PCSK9 lowering across cardiometabolic outcomes, alongside Arm 1A colocalisation posterior probabilities (PP.H4) and cross-ancestry heterogeneity p-values.

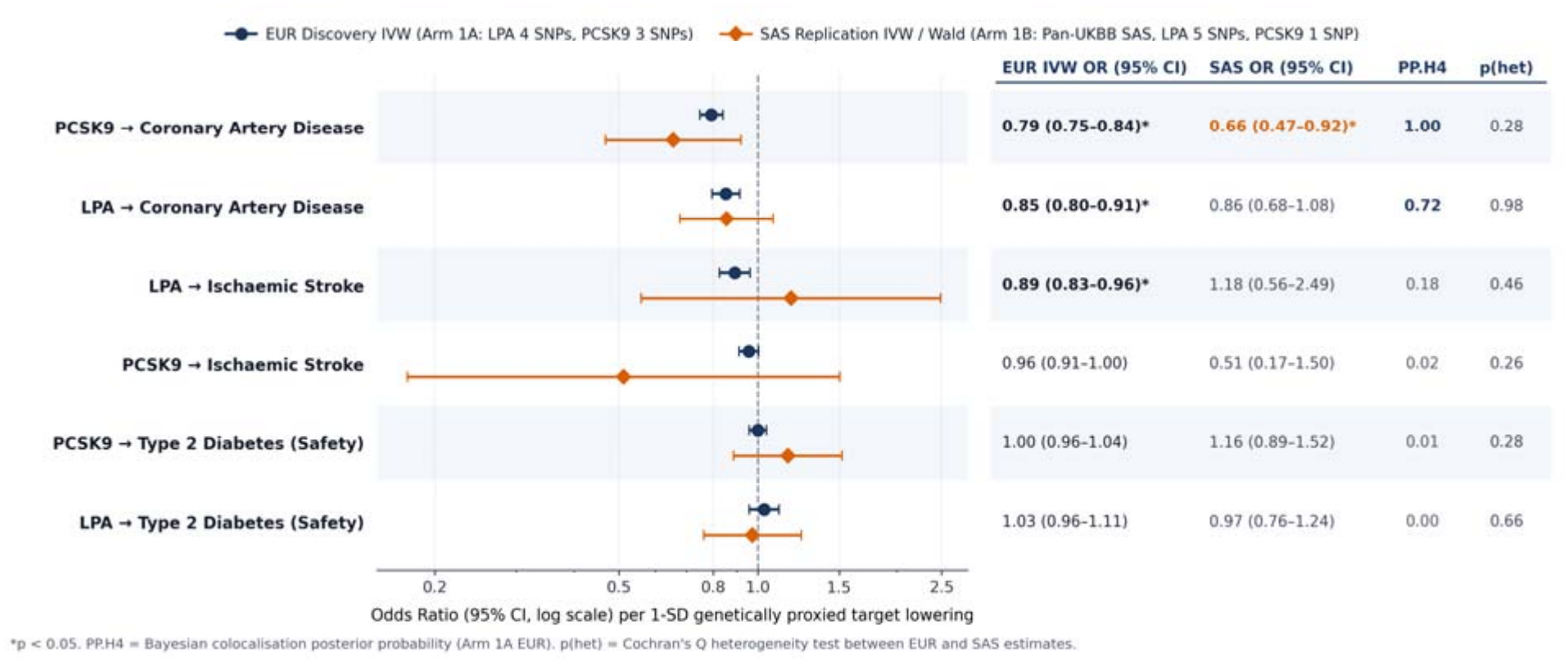

Figure 4.
GenomeIndia translational targetability and natural loss-of-function audit. Panel A compares European versus pan-Indian GenomeIndia (N = 9,768 WGS) effect allele frequencies for all independent cis-MR instruments and Arm 1A colocalisation leads (gold-bordered diamonds). Panel B contrasts natural high-confidence pLoF carrier and expected homozygote prevalence per 100,000 individuals for LPA versus PCSK9.

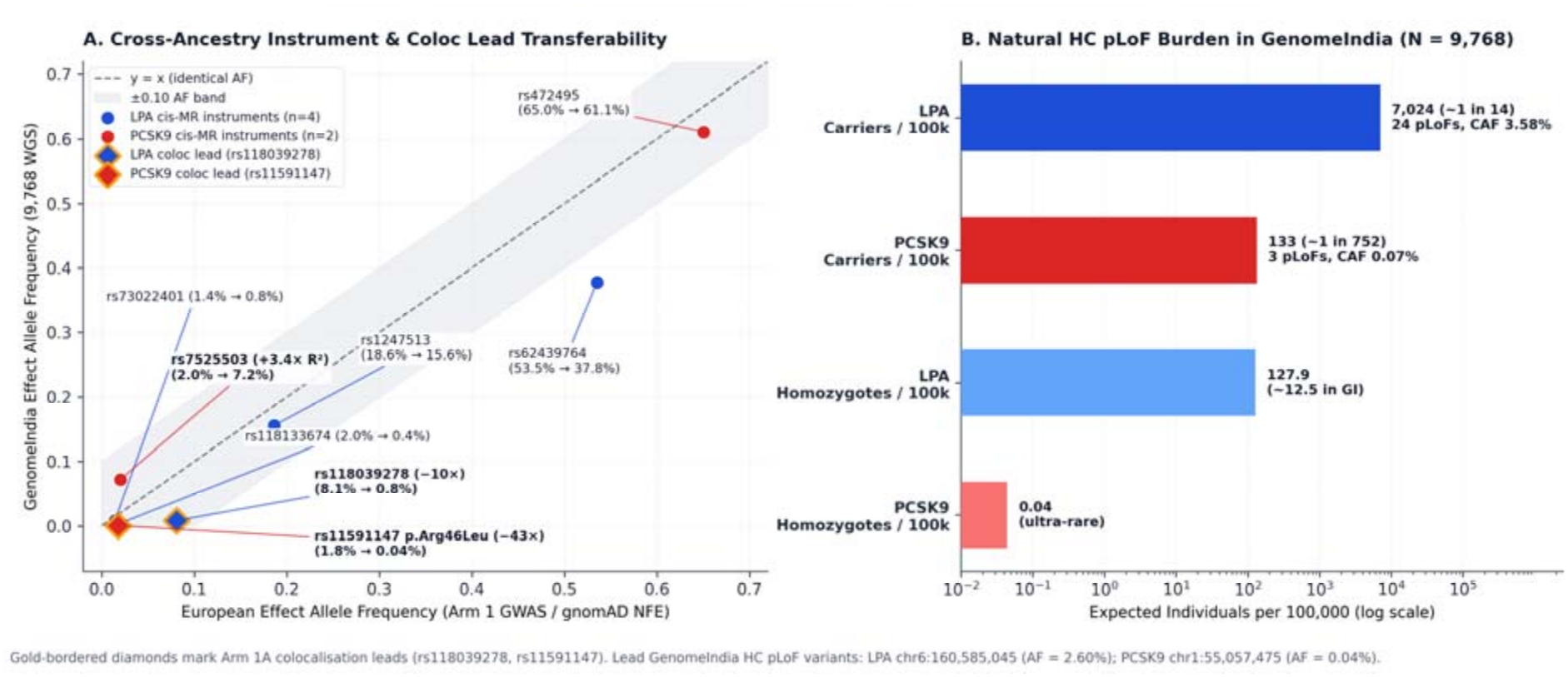

Figure 5.
Subpopulation-level deconvolution of LPA and PCSK9 variants across 83 GenomeIndia groups. Panel A shows intra-India allele-frequency dispersion across linguistic groups relative to pan-Indian (black tick) and European (gold diamond) benchmarks. Panel B ranks the top 10 Indian subpopulations by natural LPA high-confidence pLoF cumulative allele frequency, with Wahlund-corrected homozygosity comparison in the footnote.

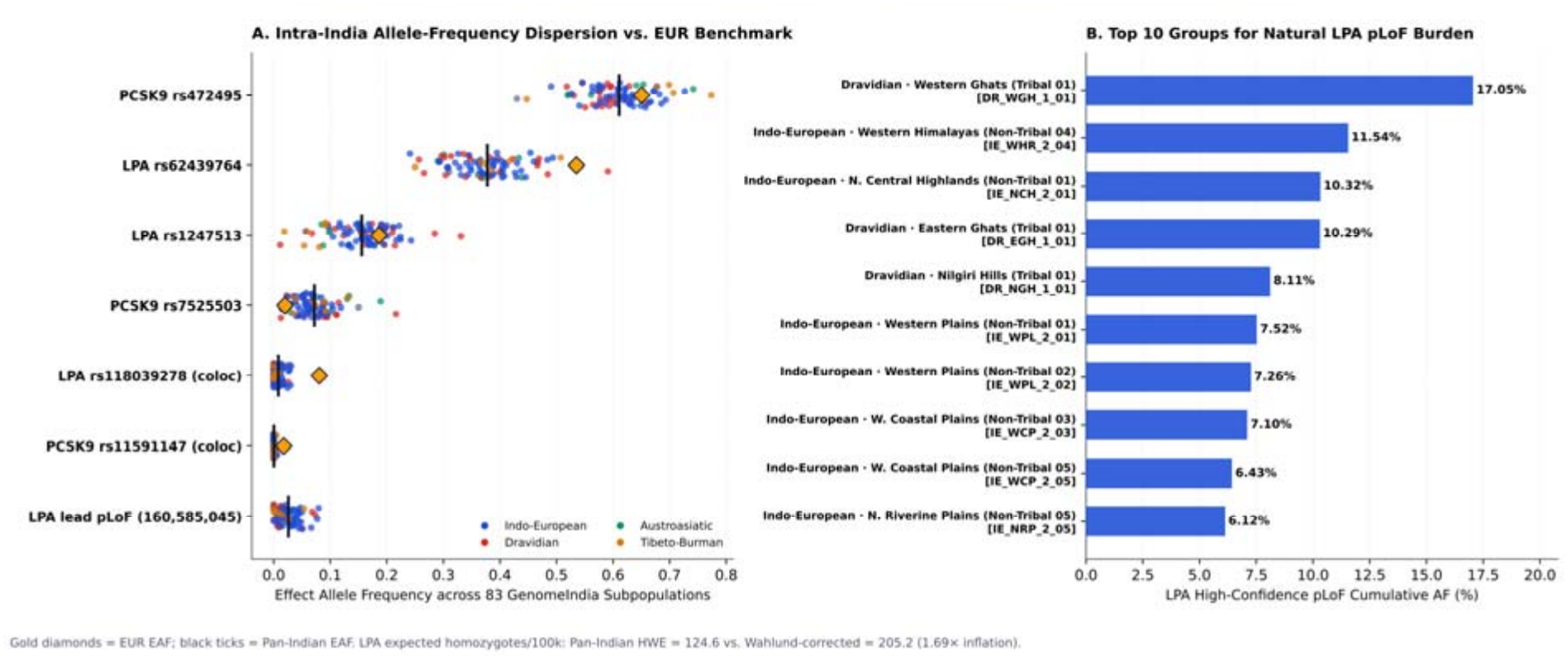

Table 1.
Multi-Ancestry Drug-Target Mendelian Randomisation and Colocalisation Summary (Arm 1A EUR vs. Arm 1B SAS)

| **Target → Outcome** | **EUR Primary IVW (Arm 1A)** | **EUR p-value** | **SAS Primary IVW / Wald (Arm 1B)** | **SAS p-value** | **Arm 1A PP.H<sub>4</sub> / Cross-Ancestry p<sub>het</sub>** |
|---|---|---|---|---|---|
| *PCSK9* → Coronary Artery Disease | OR 0.79 (0.75–0.84) [3 SNPs] | 5.26 × 10<sup>−15</sup> | OR 0.66 (0.47–0.92) [1 SNP] | 0.014 | 1.00 / 0.28 |
| *LPA* → Coronary Artery Disease | OR 0.85 (0.80–0.91) [4 SNPs] | 6.89 × 10<sup>−6</sup> | OR 0.86 (0.68–1.08) [5 SNPs] | 0.187 | 0.72 / 0.98 |
| *LPA* → Ischaemic Stroke | OR 0.89 (0.83–0.96) [4 SNPs] | 0.003 | OR 1.18 (0.56–2.49) [5 SNPs] | 0.664 | 0.18 / 0.46 |
| *PCSK9* → Ischaemic Stroke | OR 0.96 (0.91–1.00) [3 SNPs] | 0.078 | OR 0.51 (0.17–1.50) [1 SNP] | 0.224 | 0.02 / 0.26 |
| *PCSK9* → Type 2 Diabetes (Safety) | OR 1.00 (0.96–1.04) [3 SNPs] | 0.996 | OR 1.16 (0.89–1.52) [1 SNP] | 0.277 | 0.01 / 0.28 |
| *LPA* → Type 2 Diabetes (Safety) | OR 1.03 (0.96–1.11) [4 SNPs] | 0.411 | OR 0.97 (0.76–1.24) [5 SNPs] | 0.831 | <0.01 / 0.66 |
| *PCSK9* → LDL-C (Positive Control) | β −0.373 (SE 0.007) [3 SNPs] | <1 × 10<sup>−300</sup> | β −0.096 (SE 0.052) [1 SNP] | 0.067 | 1.00 / 1.37 × 10<sup>−7</sup> |
| *LPA* → LDL-C (Positive Control) | β −0.086 (SE 0.030) [4 SNPs] | 0.004 | β −0.053 (SE 0.035) [5 SNPs] | 0.132 | <0.01 / 0.49 |

*Notes:* Estimates are per 1-SD genetically proxied lowering of circulating Lp(a) or PCSK9. PP.H<sub>4</sub> = Arm 1A Bayesian colocalisation posterior probability; p<sub>het</sub> = Cochran's Q heterogeneity p-value comparing EUR and SAS primary MR estimates.

Table 2.
Pan-Indian GenomeIndia (N = 9,768 WGS) Allele-Frequency Transferability Audit of *LPA* and *PCSK9* Variants

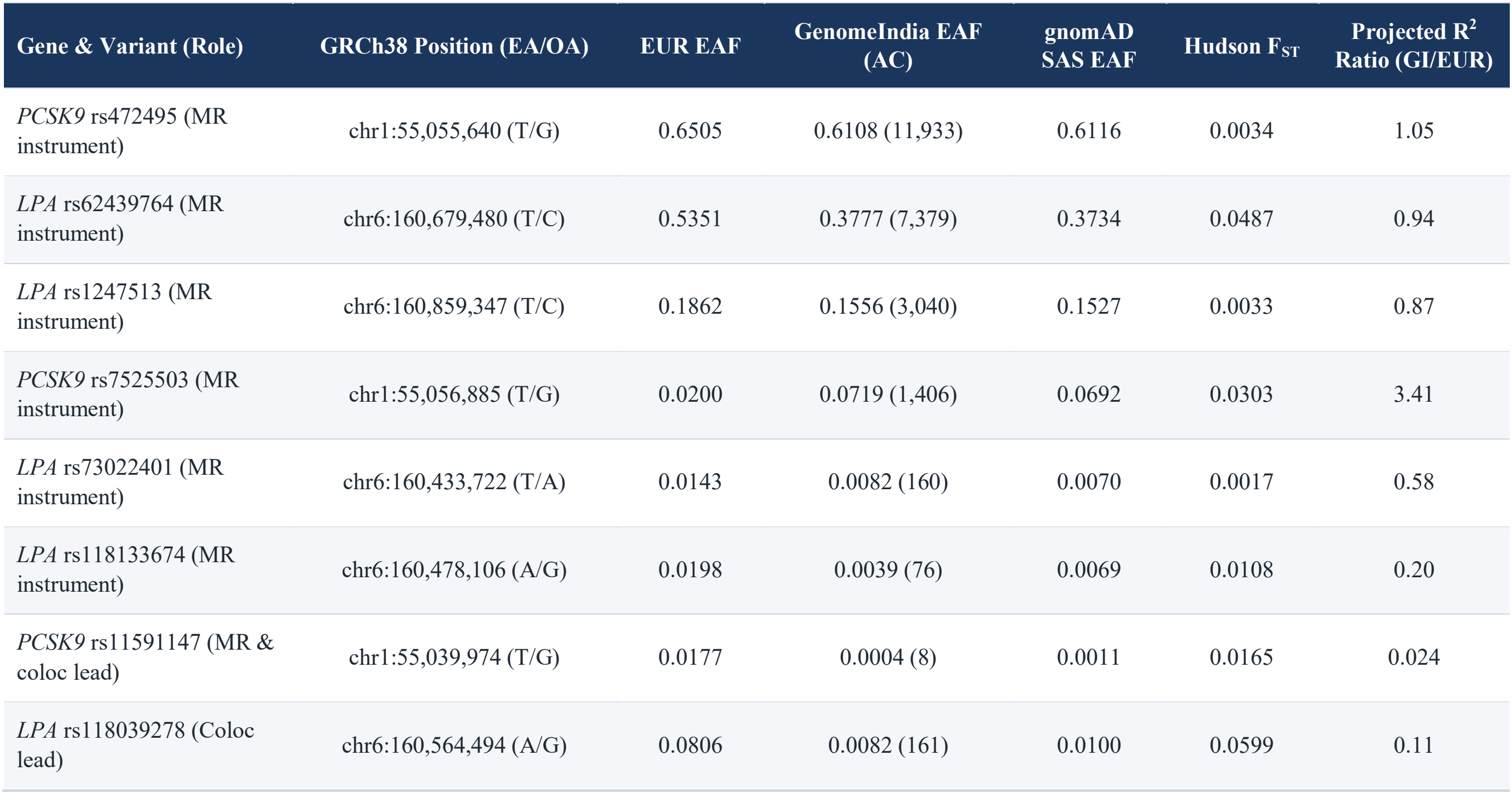

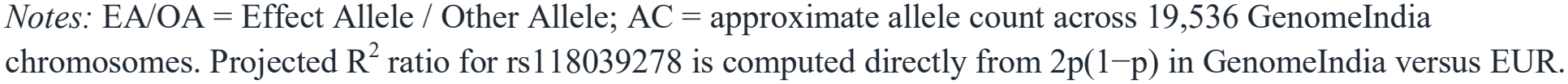

Table 3.
Natural High-Confidence pLoF Burden and Wahlund-Corrected Homozygosity Across 83 GenomeIndia Subpopulations

| **Target Gene (HC pLoFs in Pan-GI / 83-Pop)** | **Pan-Indian CAF & Carriers/100k** | **Pan-Indian HWE Homozygotes/100k** | **Wahlund-Corrected Homozygotes/100k (Inflation)** | **PopMax Subpopulation CAF & Carriers/100k** |
|---|---|---|---|---|
| *LPA* (24 / 15 variants) | 3.58% (7,024; ~1 in 14) | 124.6 (~12.2 in GI) | **205.2 (~20.0 in GI; 1.69×)** | Dravidian Western Ghats Tribal 01 (DR_WGH_1_01): 17.05% (31,190; ~1 in 3.2) |
| *PCSK9* (3 / 2 variants) | 0.07% (133; ~1 in 752) | 0.04 (<0.01 in GI) | **2.06 (~0.20 in GI; 34.0×)** | Continentally Admixed Outgroup (CAO): 4.00% (7,840; ~1 in 12.8) |

*Notes:* Pan-Indian carrier totals reflect all 24 *LPA* and 3 *PCSK9* VEP + LOFTEE HC pLoFs in 9768GI\_SummaryStats; Wahlund-corrected homozygosity (∑w<sub>i</sub>q<sub>i</sub><sup>2</sup>) and inflation factor are computed across the 15 *LPA* (pan-Indian CAF 3.53%) and 2 *PCSK9* (pan-Indian CAF 0.061%) HC pLoF variants present in the 83-subpopulation release.

Table 4.
Intra-India 83-Subpopulation Transferability Summary for Key *LPA* and *PCSK9* Variants

| **Gene & Variant** | **PopMin – PopMax AF (PopMax Group)** | **Subpops MAF ≥1% / ≥5%** | **Indo-European Mean AF** | **Dravidian Mean AF** | **Austroasiatic Mean AF** | **Tibeto-Burman Mean AF** |
|---|---|---|---|---|---|---|
| *PCSK9* rs472495 | 43.0% – 77.4% (TB Brahmaputra Valley T-01 [TB_BPV_1_01]) | 100% / 100% | 61.6% | 58.5% | 60.2% | 65.8% |
| *LPA* rs62439764 | 24.1% – 59.1% (DR Western Ghats T-01 [DR_WGH_1_01]) | 100% / 100% | 37.9% | 37.7% | 37.1% | 38.3% |
| *LPA* rs1247513 | 1.1% – 33.1% (DR Nilgiri Hills T-02 [DR_NGH_1_02]) | 100% / 97.6% | 16.3% | 17.0% | 12.7% | 6.6% |
| *PCSK9* rs7525503 | 1.3% – 21.6% (DR Nilgiri Hills T-02 [DR_NGH_1_02]) | 100% / 78.3% | 6.3% | 7.9% | 10.7% | 7.7% |
| *LPA* rs118039278 (coloc) | 0.0% – 3.1% (IE Brahmaputra Valley NT-01 [IE_BPV_2_01]) | 30.1% / **0.0%** | 1.02% | 0.57% | 0.04% | 0.21% |
| *PCSK9* rs11591147 (coloc) | 0.0% – 0.7% (IE W. Coastal Plains NT-05 [IE_WCP_2_05]) | **0.0%** / **0.0%** | 0.05% | 0.02% | 0.00% | 0.08% |
| *LPA* chr6:160585045 (lead pLoF) | 0.0% – 7.9% (IE N. Central Highlands NT-01 [IE_NCH_2_01]) | 73.5% / 8.4% | 3.16% | 1.77% | 1.24% | 1.71% |

*Notes:* GenomeIndia group abbreviations: DR = Dravidian, IE = Indo-European, TB = Tibeto-Burman; T = Tribal (\_1\_), NT = Non-Tribal (\_2\_).

**Conclusions:** Genetically proxied *LPA* inhibition confers consistent cardioprotection without glycaemic penalty across European and South Asian ancestries, while abundant, Wahlund-enriched natural *LPA* knockouts validate the biological tolerability of lifelong Lp(a) silencing in India. Because European lead variants fail uniformly across India’s 83 subpopulations, Indian health systems should prioritise equitable, once-in-a-lifetime biochemical molar Lp(a) screening over imported European SNP panels.

## 1. Introduction

South Asian populations experience atherosclerotic cardiovascular disease (ASCVD) nearly a decade earlier than European populations, frequently presenting with severe multivessel coronary artery disease (CAD) despite modest low-density lipoprotein cholesterol (LDL-C) [1, 2]. This premature cardiovascular burden unfolds alongside a massive national metabolic epidemic: the nationally representative ICMR-INDIAB-17 survey (N = 113,043) estimated 101 million Indian adults with diabetes (11.4%), 136 million with prediabetes (15.3%), and 81.2% with at least one lipid abnormality [3]. Among heritable drivers of residual ASCVD risk, lipoprotein(a) [Lp(a)]—an apolipoprotein(a)-bearing particle encoded by *LPA* on chromosome 6q25–26—is uniquely prominent in South Asia. In the multi-ethnic INTERHEART study, elevated Lp(a) (>50 mg/dL) conferred the highest population-attributable risk for myocardial infarction in South Asians (9.5%, versus 0% in Africans), independent of conventional lipids [1].

Whereas proprotein convertase subtilisin/kexin type 9 (*PCSK9*) inhibitors are established clinical mainstays for aggressive LDL-C reduction [2], dedicated *LPA*-directed nucleic acid therapeutics—including antisense oligonucleotides (pelacarsen) and extended-duration small interfering RNAs such as lepodisiran and olpasiran, which suppress circulating Lp(a) by >90%—are advancing through phase 3 cardiovascular outcome trials [4–6]. Before these high-cost biologicals enter clinical and public health practice in India, three translational questions require answers:

1. **Cross-ancestry causal efficacy and metabolic safety:** Does genetically proxied *LPA* lowering deliver CAD and ischaemic stroke protection comparable to *PCSK9* inhibition without exacerbating type 2 diabetes (T2D)—a concern flagged in European consensus guidelines for very low Lp(a) [4]—and are effects concordant between Europeans and South Asians?
2. **Pan-Indian and subpopulation-level genetic transferability:** Do European-derived *LPA* and *PCSK9* instruments and colocalised causal leads remain informative across India’s diverse linguistic and geographic subpopulations, or would deploying Eurocentric SNP panels exacerbate health disparities [7]?
3. **Natural human knockout burden under Indian endogamy:** How frequently do high-confidence predicted loss-of-function (pLoF) alleles occur in India, and how does subpopulation endogamy (the Wahlund effect) shape true natural homozygote prevalence?

Whole-genome sequencing of 9,768 unrelated individuals across 83 Indian subpopulations by the GenomeIndia consortium [8] now enables direct subpopulation-resolved translational auditing of European drug-target Mendelian randomisation (MR) findings. Here, we integrate European discovery MR and Bayesian colocalisation (Arm 1A), South Asian cross-ancestry replication (Arm 1B), and pan-Indian plus 83-subpopulation GenomeIndia transferability and Wahlund-corrected pLoF audits (Arm 2) for *LPA* benchmarked against *PCSK9*.

## 2. Methods

### 2.1 Study Design and Public Data Sources

We executed a two-arm translational genomic study adhering to STROBE-MR reporting guidelines [9] using exclusively de-identified, summary-level genetic datasets aligned to the GRCh38 human reference assembly [10] and retrieved via the NHGRI-EBI GWAS Catalog [11], Synapse, FinnGen, Pan-UK Biobank, and Indian Biological Data Centre (IBDC) portals.

- **Arm 1A (European Discovery MR and Colocalisation):** Genetic associations for plasma Lp(a) were obtained from UK Biobank [12] via Loya et al. (GCST90468081, N = 394,642) [13] and for circulating PCSK9 protein levels from UKB-PPP (syn51364943, N = 54,219) [14]. Positive-control LDL-C summary statistics were sourced from GLGC 2021 (GCST90239658) [15]. Clinical outcomes comprised CAD from Aragam et al. (GCST90132314; 181,522 cases, 984,168 controls) [16], ischaemic stroke from GIGASTROKE (GCST90104540; 62,100 cases, 1,234,808 controls) [17], and T2D from FinnGen Release 10 (finngen_R10_T2D; 65,085 cases, 335,112 controls) [18], selected specifically to enforce zero sample overlap with UK Biobank exposures for unbiased metabolic safety testing.
- **Arm 1B (South Asian Cross-Ancestry Replication):** South Asian outcome summary statistics were retrieved from Pan-UK Biobank Central/South Asian (CSA/SAS) GWAS (∼8,849 participants) [19] covering CAD (PanUKBB_CSA_411.4), ischaemic stroke (PanUKBB_CSA_I63), T2D (PanUKBB_CSA_250.2), and LDL-C (PanUKBB_CSA_30780).
- **Arm 2 (GenomeIndia Pan-Indian & 83-Subpopulation Audit):** Pan-Indian and subpopulation-specific allele frequencies across 9,768 whole genomes (19,536 chromosomes across 83 subpopulations spanning Indo-European, Dravidian, Austroasiatic, Tibeto-Burman, and isolated lineages) were extracted from GenomeIndia (9768GI_SummaryStats) [8] and benchmarked against gnomAD v4 non-Finnish European (NFE) and South Asian (SAS) reference populations [20, 21]. Because Department of Biotechnology (DBT) policy restricts releasing specific ethnicity names, GenomeIndia encodes each group using a standardized linguistic–biogeographic–tribal identifier (XX_YYY_N_MM, where 1 denotes tribal and 2 non-tribal, plus CAO for the continentally admixed outgroup of predominantly African origin) [8].

### 2.2 Drug-Target MR, Colocalisation, and Sample-Overlap Framework

For *LPA* and *PCSK9*, cis-acting instruments were selected within ±100 kb of canonical gene boundaries at p < 5 × 10^−8^ and LD-clumped at r^2^ < 0.001 using PLINK 1.9 [22], with instrument strength quantified by the F-statistic (F > 10 required). Primary causal estimates were computed using inverse-variance weighted (IVW) or single-SNP Wald ratio estimators implemented in the TwoSampleMR [23] and MendelianRandomization [24] R packages, supported by LD-adjusted IVW (r^2^ < 0.10), weighted median [25], MR-Egger intercept [26], and Cochran’s Q sensitivity analyses. All estimates were oriented per 1-SD genetically proxied lowering of circulating Lp(a) or PCSK9.

Regarding sample overlap [27], Arm 1A constitutes a strict zero-overlap two-sample MR for T2D safety (UK Biobank vs. FinnGen R10) and a two-sample summary-level MR with partial UK Biobank overlap for CAD, ischaemic stroke, and LDL-C; given mean instrument F-statistics exceeding 700 (*PCSK9*) and 1,700 (*LPA*), weak-instrument bias from partial overlap (scaling as ∼1/F) is negligible [27]. Arm 1B applies two-sample MR estimators to overlapping Pan-UK Biobank South Asian summary statistics (mean F = 39.9–181.6). Bayesian colocalisation (coloc.abf, PP.H_4_ ≥ 0.70 indicating shared causality) [28] and cross-ancestry Cochran’s Q heterogeneity tests (p_het_ > 0.05 indicating cross-ancestry consistency) were performed for all target–outcome pairs.

### 2.3 GenomeIndia Transferability and Wahlund-Corrected pLoF Audit

Every Arm 1 cis-instrument, Arm 1A colocalisation lead, and high-confidence Ensembl VEP [29] plus LOFTEE [20] pLoF variant was aligned on GRCh38 against GenomeIndia (pan-Indian and all 83 subpopulations) [8] and gnomAD v4 [20, 21]. Pan-Indian divergence was quantified via ΔEAF (EAF_GI_ − EAF_EUR_), Hudson’s F_ST_ [30], and projected variance-explained ratio:

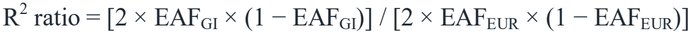

Across the 83 subpopulations, we calculated PopMin, median, interquartile range, PopMax, proportion of groups maintaining MAF ≥ 1% and ≥ 5%, and linguistic-group mean frequencies. For high-confidence pLoF variants present in the 83-subpopulation callset, per-subpopulation cumulative allele frequencies (q_i_) were aggregated to contrast pan-Indian Hardy–Weinberg expected homozygosity (q_pan_^2^) against Wahlund-corrected expected homozygosity (∑w_i_q_i_^2^) and the Wahlund inflation factor [∑w_i_q_i_^2^ / (∑w_i_q_i_)^2^]. Statistical MR and colocalisation workflows were executed in R [31], and GenomeIndia subpopulation deconvolution, Wahlund modelling, and publication figures were implemented in Python [32]. Complete reproducible scripts are publicly archived on GitHub (https://github.com/atanubiochem-stack/lpa-pcsk9-multiancestry-mr-genomeindia) and Zenodo (https://doi.org/10.5281/zenodo.25157960).

### 2.4 Ethics Statement

This study analysed exclusively de-identified, publicly available summary-level genomic statistics with no individual-level patient contact. An ethics waiver was obtained from the Institutional Ethics Committee (IEC), All India Institute of Medical Sciences (AIIMS) Kalyani, in accordance with the Indian Council of Medical Research (ICMR) National Ethical Guidelines for Biomedical and Health Research Involving Human Participants (2017) [33], under which secondary analysis of anonymized public summary data is exempt from individual informed consent.

## 3. Results

### 3.1 Multi-Ancestry Drug-Target MR and Colocalisation (Arm 1A & Arm 1B)

Both targets exhibited strong European cis-instruments (mean F > 700 for *PCSK9*; > 1,700 for *LPA*) and passed LDL-C positive-control validation (Table 1). Genetically proxied *LPA* lowering significantly reduced CAD risk in Europeans with strong Bayesian colocalisation support (PP.H_4_ = 0.72), closely matching *PCSK9* inhibition (PP.H_4_ = 1.00; Table 1, Figure 2). South Asian replication in Pan-UK Biobank yielded virtually identical CAD effect size for *LPA* with zero cross-ancestry heterogeneity (p_het_ = 0.98) and replicated statistically significant CAD protection for *PCSK9* (p = 0.014, p_het_ = 0.28).

In European ischaemic stroke, *LPA* lowering showed nominal protection without definitive colocalisation (PP.H_4_ = 0.18), while South Asian stroke estimates were wide due to limited case counts yet statistically consistent with European effects (p_het_ > 0.25). Crucially, neither target increased T2D risk in zero-overlap FinnGen R10 or Pan-UK Biobank South Asians (all p > 0.27), and colocalisation excluded a shared causal variant for *LPA*–T2D (PP.H_4_ < 0.001). South Asian sensitivity analyses showed no directional pleiotropy (all MR-Egger intercept p ≥ 0.57) or instrument heterogeneity (all Cochran’s Q p ≥ 0.14).

### 3.2 Pan-Indian Allele-Frequency Transferability Audit (Arm 2A)

All seven independent Arm 1A cis-MR instruments and both colocalisation leads (*LPA* rs118039278 and *PCSK9* rs11591147) were captured in GenomeIndia, with pan-Indian frequencies closely tracking gnomAD v4 SAS across every locus (Table 2, Figure 4A). However, European colocalisation leads suffered dramatic frequency attenuation: *LPA* rs118039278 declined 10-fold from European-common to India-rare (F_ST_ = 0.060), and *PCSK9* rs11591147 (p.Arg46Leu) fell 43-fold to ultra-rare status (8 alleles across 19,536 chromosomes; 97.6% loss in projected R^2^). Conversely, *PCSK9* rs7525503 was 3.6-fold more frequent in India than in Europeans, increasing projected variance explained 3.41-fold.

In the pan-Indian VEP + LOFTEE audit (24 *LPA* and 3 *PCSK9* HC pLoFs), natural *LPA* pLoF carriers were 53-fold more prevalent than *PCSK9* pLoF carriers (∼1 in 14 vs. ∼1 in 752 individuals; Table 3, Figure 4B).

### 3.3 83-Subpopulation Deconvolution and Wahlund Homozygosity (Arm 2B)

Deconvolving allele frequencies across all 83 GenomeIndia subpopulations exposed pronounced intra-India heterogeneity masked by pan-Indian averages (Tables 3 & 4, Figure 5):

- **Uniform failure of European colocalisation leads across India:** *LPA* rs118039278 reached MAF ≥ 5% in **0%** of the 83 subpopulations (PopMax = 3.07% in Indo-European Brahmaputra Valley Non-Tribal 01 [IE_BPV_2_01]) and exhibited a steep linguistic cline (Indo-European mean 1.02% vs. Dravidian 0.57%, Tibeto-Burman 0.21%, and Austroasiatic 0.04%). *PCSK9* rs11591147 failed to reach even 1% MAF in **any** of the 83 subpopulations (PopMax = 0.71%; median = 0.00%).
- **Pan-Indian stability of Indian-enriched and common instruments:** By contrast, *PCSK9* rs7525503 maintained MAF ≥ 1% in **100%** and MAF ≥ 5% in **78.3%** of all 83 subpopulations (Austroasiatic mean 10.65%; PopMax 21.62% in Dravidian Nilgiri Hills Tribal 02 [DR_NGH_1_02]), while *PCSK9* rs472495 and *LPA* rs62439764 were common (MAF ≥ 5%) in 100% of subpopulations.
- \**Wahlund inflation and founder enrichment of natural* LPA *knockouts: Across the 15* LPA *HC pLoF variants present in the 83-subpopulation callset, accounting for subpopulation structure increased expected natural* LPA *homozygotes 1.69-fold, from 124.6 per 100,000 under pan-Indian HWE to 205.2 per 100,000 (∼20.0 expected homozygotes within GenomeIndia; Table 3). The lead pan-Indian* LPA *pLoF (chr6:160585045:C>T) exceeded 1% MAF in 73.5% of subpopulations (peaking at 7.94% in Indo-European North Central Highlands Non-Tribal 01 [IE_NCH_2_01]), while tribal founder enrichment of chr6:160548661:T>C (10.23% AF) elevated total* LPA *pLoF CAF to 17.05% in Dravidian Western Ghats Tribal 01 (DR_WGH_1_01; ∼1 in 3.2 carriers; 2,906 expected homozygotes per 100,000; Figure 5B). Similarly, a single isolated-group founder variant (chr1:55063542:C>A, 4.00% AF in the continentally admixed outgroup of predominantly African origin [CAO]) drove a 34.0-fold Wahlund inflation in expected* PCSK9* homozygotes (2.06 vs. 0.04 per 100,000).

## 4. Discussion

Integrating multi-ancestry drug-target MR with 83-subpopulation whole-genome sequencing from GenomeIndia yields actionable clinical, laboratory, and public health conclusions for India.

### 4.1 Conserved Cardioprotection Without Glycaemic Penalty

Genetically proxied *LPA* lowering confers CAD risk reduction comparable to *PCSK9* inhibition, with virtually identical effect estimates in South Asians (p_het_ = 0.98). Although Pan-UK Biobank SAS confidence intervals crossed unity due to modest case counts, the exact directional alignment and absence of heterogeneity support conserved therapeutic efficacy in South Asians. Equally reassuring for India’s dual CAD–diabetes epidemic [3], zero-overlap FinnGen R10 and Pan-UK Biobank SAS analyses showed no T2D risk signal for either target, and colocalisation excluded shared *LPA*–T2D causality (PP.H_4_ < 0.001)—directly addressing metabolic safety concerns raised in the 2022 European Atherosclerosis Society (EAS) consensus [4].

### 4.2 Why European SNP Panels Fail Across India’s 83 Subpopulations

Consistent with broader evidence that Eurocentric genetic risk scores exacerbate health disparities in non-European populations [7], our subpopulation audit demonstrates that porting European-derived *LPA* or *PCSK9* lead variants into Indian clinical laboratories is systematically flawed. Neither *LPA* rs118039278 nor *PCSK9* rs11591147 reached common frequency (MAF ≥ 5%) in any of India’s 83 subpopulations, and rs118039278 showed a steep 25-fold gradient from Indo-European (1.02%) down to Austroasiatic (0.04%) communities. Where Indian pharmacogenomic or MR instruments are required, pan-Indian calibrated loci such as *PCSK9* rs7525503 (common in 78.3% of Indian subpopulations) offer far higher statistical power than European-centric coding leads.

### 4.3 Wahlund-Enriched Natural *LPA* Knockouts Validate Lifelong Safety

Accounting for India’s endogamous population structure raised expected natural *LPA* homozygotes by 69% (to 205.2 per 100,000), with specific founder communities such as Dravidian Western Ghats Tribal 01 (DR_WGH_1_01, 17.05% CAF) and Indo-European Western Himalayas Non-Tribal 04 (IE_WHR_2_04, 11.54% CAF) groups harbouring natural *LPA* pLoF carriers at rates between 1 in 3 and 1 in 5 individuals. This widespread natural knockout burden in healthy population cohorts provides strong in-population genetic reassurance that profound, lifelong hepatic *LPA* silencing (>90% reduction achieved by siRNAs such as lepodisiran [5, 6]) is biologically well tolerated in Indians.

### 4.4 Public Health, Diagnostic Equity, and Implementation Implications for India

From a health-system perspective, our findings carry four concrete policy implications for cardiovascular prevention in India:

- **Equitable diagnostic stewardship via once-in-a-lifetime biochemical Lp(a) testing:** Because Eurocentric SNP panels perform unequally across India’s linguistic and tribal groups, relying on imported genetic screening would widen regional health disparities [7]. Instead, Indian tertiary cardiology and biochemistry networks—aligned with the 2022 EAS consensus [4] and the National Programme for Prevention and Control of Non-Communicable Diseases (NP-NCD)—should prioritise **universal, once-in-a-lifetime direct biochemical Lp(a) measurement** using molar (nmol/L), apo(a) kringle IV type 2 isoform-independent assays standardised across NABL-accredited laboratories.
- **Tiered therapeutic prioritisation in resource-constrained settings:** Emerging *LPA* RNA therapies and *PCSK9* biologicals will initially carry prohibitive costs for public-sector health systems. Mirroring the Lipid Association of India (LAI) 2024 Consensus Statement IV [2], public health implementation should adopt risk-stratified prioritisation—anchoring foundational care on affordable high-intensity statins, ezetimibe, and bempedoic acid while targeting novel *LPA*/*PCSK9* therapies toward premature ASCVD (<55 years), recurrent events despite optimal LDL-C control, and familial hypercholesterolaemia, alongside early tiered-pricing and domestic manufacturing readiness.
- **Dual CAD–diabetes public health synergy:** With over 101 million Indian adults living with diabetes and 136 million with prediabetes [3], confirming that genetically proxied *LPA* lowering carries no detectable glycaemic penalty positions Lp(a)-targeted therapy as a metabolically safe adjunct alongside statin therapy in high-insulin-resistance Indian cohorts.
- **Stratified clinical trial recruitment and ethical tribal governance:** Because natural *LPA* pLoF prevalence varies >10-fold across India’s 83 groups, phase 3 and post-marketing cardiovascular trials should recruit across multiple Indian linguistic and geographic strata rather than single urban cohorts. Any future recall-by-genotype phenotyping of natural *LPA* knockouts in founder tribal communities (Dravidian Western Ghats Tribal 01 [DR_WGH_1_01], Dravidian Eastern Ghats Tribal 01 [DR_EGH_1_01], and Dravidian Nilgiri Hills Tribal 01 [DR_NGH_1_01]) must strictly adhere to ICMR tribal-research ethics [33], incorporating community consultation, equitable benefit-sharing, and clear non-stigmatising communication that *LPA* loss-of-function represents a *protective* physiological trait.

### 4.5 Strengths and Limitations

Key strengths include benchmarking *LPA* against *PCSK9*, zero-overlap T2D safety testing, Bayesian colocalisation, and 83-subpopulation Wahlund deconvolution across 9,768 Indian whole genomes. Limitations include modest South Asian case counts in Pan-UK Biobank SAS (producing wide stroke intervals and a single genome-wide significant *PCSK9* instrument), linear lifelong effect assumptions inherent to summary-level MR, and the absence of linked individual-level plasma Lp(a) measurements in GenomeIndia summary releases.

## 5. Conclusions

Genetically proxied *LPA* inhibition reduces CAD risk comparably to *PCSK9* inhibition without detectable diabetogenic harm, with concordant effect direction in South Asians. Uniform failure of European colocalisation leads across India’s 83 subpopulations underscores that equitable cardiovascular prevention in India requires universal, isoform-independent biochemical Lp(a) screening rather than Eurocentric SNP panels, while Wahlund-corrected natural *LPA* knockout prevalence (205.2 expected homozygotes per 100,000) supports the biological safety of lifelong *LPA*-targeted therapies in South Asia.

## Data Availability

All custom R and Python analysis scripts developed for GWAS locus extraction and harmonisation (preprocess_gwas_loci.py), multi-ancestry drug-target Mendelian randomisation and Bayesian colocalisation (arm1_lpa_pcsk9_drug_target_mr.R), pan-Indian GenomeIndia transferability and pLoF auditing (arm2_genomeindia_translational_audit.py), 83-subpopulation deconvolution and Wahlund homozygosity modelling (arm2b_genomeindia_83subpop_audit.py), and publication figure generation (generate_figures.py) are openly available on GitHub at https://github.com/atanubiochem-stack/lpa-pcsk9-multiancestry-mr-genomeindia and permanently archived on Zenodo at https://doi.org/10.5281/zenodo.25157960.

## Ethics Waiver

Obtained from the Institutional Ethics Committee (IEC), AIIMS Kalyani (secondary analysis of anonymized public summary-level genomic data).

## Funding & Competing Interests

No funding received. The authors declare no competing financial or non-financial interests.

## Declarations

### Ethics Approval and Consent to Participate

An ethics waiver was obtained from the Institutional Ethics Committee (IEC), All India Institute of Medical Sciences (AIIMS) Kalyani, for this secondary analysis of anonymized, publicly available summary-level genomic datasets in accordance with the ICMR National Ethical Guidelines (2017) [33]. Individual informed consent was not applicable.

### Data Availability Statement

All datasets analysed in this study are publicly available summary-level genomic statistics aligned to GRCh38 [10]: plasma Lp(a) (GCST90468081) [13], LDL-C (GCST90239658) [15], CAD (GCST90132314) [16], and ischaemic stroke (GCST90104540) [17] via the NHGRI-EBI GWAS Catalog [11] (https://www.ebi.ac.uk/gwas/); circulating PCSK9 protein QTLs (syn51364943) [14] via Synapse (https://www.synapse.org/Synapse:syn51364943); T2D summary statistics (finngen_R10_T2D) via FinnGen Release 10 [18] (https://www.finngen.fi/en/access_results); South Asian GWAS summary statistics via Pan-UK Biobank [19] (https://pan.ukbb.broadinstitute.org/downloads/index.html); population reference allele frequencies via gnomAD v4 [20, 21] (https://gnomad.broadinstitute.org/); and pan-Indian plus 83-subpopulation whole-genome summary statistics (9768GI_SummaryStats) via GenomeIndia / Indian Biological Data Centre (IBDC) [8] (https://ibdc.dbt.gov.in/genomeindia/loadindex). No individual-level patient data were generated or accessed.

### Funding

This study received no specific grant from any funding agency in the public, commercial, or not-for-profit sectors.

### Competing Interests

The authors declare no competing financial or non-financial interests.

### Author Contributions

AKD (Principal Investigator; ORCID: 0000-0002-8413-3454) conceived and supervised the study, validated clinical and public health interpretation, and critically revised the manuscript. SM performed data harmonisation, MR and colocalisation analyses, GenomeIndia pan-Indian and 83-subpopulation audits, figure generation, and initial manuscript drafting. Both authors read and approved the final manuscript.

### Declaration of Generative AI and AI-Assisted Technologies in the Writing Process

During the preparation of this manuscript, the authors used generative AI tools (Google Gemini) solely to assist with language editing, document formatting, reference verification, and drafting/debugging of bioinformatics analysis scripts. All statistical and genomic analyses were independently executed by the authors on local computing infrastructure; the authors thoroughly reviewed, verified, and take full responsibility for all data, results, interpretations, and content of the publication.

## Notes

### Competing Interest Statement

The authors have declared no competing interest.

